# Extreme wet-bulb temperatures and healthcare service resilience in Malawi: historical associations and future projections

**DOI:** 10.64898/2026.12.09.26370053

**Authors:** Rachel E. Murray-Watson, Tara D. Mangal, Sangeeta Bhatia, Bingling She, Bongani Chikwapulo, Joseph H. Collins, Timothy B. Hallett, Margherita Molaro

## Abstract

High temperatures threaten health systems in Sub-Saharan Africa, but to date little research has been focused on how it impacts elective appointments such as cancer screenings or family planning appointments. Using data from Malawi between 2016 and 2024, we linked Wet Bulb Globe Temperature (WBGT - a metric of heat stress that accounts for humidity) - and electronic health records for seven services. We used Poisson quasi-maximum-likelihood to compare the impact of the monthly maximum 5-day WBGT, using splines to account for the non-linear response to WBGT. We found that in months where the WBGT exceeded the national 95^th^ percentile (approximately 32°C), WBGT was associated with deficits in cervical screening (3.8%; 95% CI 3.6–4.0), outpatient attendance (1.7%; 1.4–2.0), family planning (1.6%; 1.6–1.7) and inpatient admissions (1.3%; 1.1–1.4). However, antenatal and postnatal visits increased. There were strong regional variations, with more missed appointments in the Southern Region. As a point of comparison, using WBGT calculated on ERA5 outputs from between 1941-1949, hot months were less frequent under the 1940s climate, and warming since then is associated with 14–31% of the services lost in hot months in 2016–2024 for outpatient, inpatient and family planning services, but not for cervical screening. We then used the associations and projected forward using CMIP6 data and service volumes estimated by the *Thanzi La Onse* model; under SSP2-4.5, we estimate that about 380,000 family planning visits and 4,000 cervical screenings would be lost in hot months between 2025 and 2040. These results show that higher WBGT is associated with changing patterns of use of elective health services in Malawi, providing potential targets for adaptation.

## Introduction

A hallmark of climate change has been increased temperatures: worldwide, once-rare temperature thresholds are regularly exceeded [23, 11], a trend that is only anticipated to worsen. And though it is a global phenomenon, the rate of increase is not even: in parts of Africa, temperatures are rising at a rate significantly higher than the global average [39]. The region is also among the least able to adapt to such rapid changes, leaving its population extremely vulnerable to heat-related illnesses and associated disruptions [39, 38, 1].

Several health-related metrics of heat stress have been derived to account for the compounding dangers of high temperatures and humidity [8]. The International Standards Organization (ISO) recommends the use of Wet Bulb Globe Temperature (WBGT) as a composite index of human thermal stress. Accounting for multiple meteorological variables, including air temperature, humidity, and solar radiation, WBGT responds to a range of varying climates, not just increases in temperature. There is strong physiological evidence that when high temperatures and humidity coincide, the human body’s cooling mechanisms become less effective [8, 2]. This leaves those exposed at a higher risk of related illnesses such as heat exhaustion or heat stroke [16, 41], alongside premature births [42, 27, 4], cardiovascular disease [35], emergency room visits [41], and overall increase in mortality [14]. Those that are over 65 years, under 12 years, with a pre-existing cardiac or respiratory condition, are unsheltered, pregnant, or work outdoors are particulalry at-risk [37], serving to accentuate existing inequalities.

As well as correlating with ill-health, these high WBGTs has the potential to disrupt the healthcare provision. Increased demand for hospital care strains systems already struggling with capacity [1, 33]. Worker productivity drops as WBGT climbs, impeding the ability of healthcare workers to provide care [13, 36]. Patients may also delay or forgo care: in Burkina Faso, healthcare workers reported that women who must walk to clinics are less likely to do so in extreme heat [19]. Though the evidence is limited, there is also a negative association between both high and low extreme temperatures and missed voluntary medical appointments such as vaccinations or screenings [26, 12]. Conversely, heat-related illness may increase attendance for unplanned care, as seen in emergency hospitalisations of pregnant women during extreme heat [17].

Understanding the relationship between WBGT and health service utilisation is fundamental to planning healthcare delivery and preparing for climate change. However, the relationship between has not been studied, and the overall heat-health service relationship has not been examined in low- and middle-income countries. In this paper, we attempt to address this limitation by quantifying the historic relationship between WBGT and seven types of health services in Malawi. Located in South East Africa, Malawi has been highlighted as very vulnerable to climate change, both because of its high exposure to weather extremes and its lack of adaptation capacity [3]. The majority of Malawians work outdoors, creating additional exposure to occupational heat stress: approximately 88% of employed Malawians work in agriculture [5], predominantly in smallholder farming. Working in heat stress conditions is associated with heat strain, kidney disease, and reduced productivity [13].

Malawi’s climate is characterised by a hot, wet season (November–April) and a cool, dry season (May-August), and given the composite nature of WBGT, extremes of the metric can be experienced in both [9]. A study has highlighted Malawi’s exposure to high WBGT [9], noting that more research is needed on the health impacts of these extremes.

We investigated seven types of appointment: five specific services (total and follow-up family planning visits, cervical cancer screening, antenatal care, and postnatal care within two weeks of birth) and two generic appointment types (outpatient attendance and inpatient admissions). In choosing these two broad categories, we hoped to approximate WBGT-mediated disruptions to demand (via the voluntary appointments) and supply. We then use the estimated relationship to project the future WBGT-related disruption under varied Shared Socioeconomic Pathways (SSP) between 2025 and 2040, to show the impact of near-term climate change. Finally, to provide a point of comparison, we used WBGT calculated on reanalysis data from 1941 - 1949 to assess the impact of the rapid warming during the latter half of the 20th century.

## Methods

We aimed to investigate the association between WBGT and service utilisation across a range of services in Malawi between 2016 and 2024, and use this relationship to estimate future WBGT-related disruptions. To do this, we first calculated WBGT for each facility from gridded climate data and processed routine health service data. We then used regression models to relate the two, accounting for a range of covariates, and used this relationship to project forward using estimates of future climate alongside outputs from an individual-based model of Malawi’s healthcare system to quantify the projected appointments. Finally, as a point of comparison, we calculated WBGT on data for 1941-1949 and estimated the impact on service utilisation under this lower-warming counterfactual.

### Calculating Wet Bulb Globe Temperature

We follow the Liljegren method for calculating WBGT [21], using the following formula:

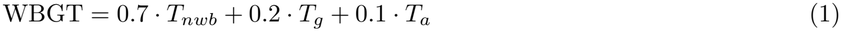

where *T_nwb_* is the natural wet bulb temperature, *T_g_* is the globe temperature, and *T_a_* is the ambient air temperature at 2m, all in °C.

To establish the historical relationship between WBGT and the health service, we use ERA5 reanalysis data to calculate the metrics needed for Equation 1. Specifically, we used: temperature at 2m (K), dewpoint temperature at 2m (K), the 10m U- and V-components of wind (m/s), surface solar radiation downwards (J/m²), total sky direct solar radiation at surface (J/m²), and surface pressure (Pa). For details on how these were used to calculate WBGT, see Supplementary Information .

All variables were available hourly at a 0.25° spatial resolution. Using these hourly inputs, we computed WBGT at each hour and extracted the daily maximum and minimum as the daytime and nighttime brackets, respectively. For each bracket we then derived two monthly indices over 2011–2024: WBGT5x, defined as the highest 5-day running-mean WBGT within each month, and the monthly mean. These indices were adapted from the Expert Team on Climate Change Detection and Indices’ temperature-related indices [10].

We also acknowledge that there may be delays in reporting appointments, or that appointments missed in one month may be sought in the next. Consequently, for each WBGT variable, we included a 1-month lag such that the monthly number of appointments is responding to WBGT5x*_t_* and WBGT5x*_t−_*_1_. Given that it is extreme temperatures that most impact health service utilisation, we use WBGT5x in the main text, and include the mean monthly value as a sensitivity analysis in the Supplementary Information.

For future projections we used NASA Earth Exchange Global Daily Downscaled Projections (NEX-GDDP-CMIP6, [34]), bias-corrected downscaled projections available daily at 0.25°. As these provide only daily resolution, we used the daily maximum/minimum temperature and daily-mean radiation, wind and humidity, and computed the same monthly-mean and WBGT5x indices for 2025–2040. As fewer variables were available from NEX-GDDP-CMIP6 compared to ERA5, we made two simplifying assumptions. Surface pressure was set to the per-grid-cell mean over 2010–2024 (national mean 922hPa), and the direct-beam fraction of shortwave radiation was set to the per-grid-cell, calendar-month mean of ERA5 daytime values.

We examined three Shared Socioeconomic Pathways (SSPs), which combine alternative greenhouse-gas emission scenarios and trajectories of socioeconomic development trajectories (accounting for factors such as inequality, migration, population growth, and technological advances). We selected three divergent scenarios: SSP1-2.6, representing a sustainability-oriented pathway with low greenhouse-gas emissions and warming; SSP2-4.5, representing a middle-of-the-road, business-as-usual scenario; and SSP5-8.5, representing fossil-fuelled development with high emissions.

We used a subset of all models available from NEX-GDDP-CMIP6 to build our own ensemble, comprising the models that had the lowest, median, and highest WBGT between 2025 and 2040 (Table 1). There is very little variation between each SSP and between models within an ensemble, likely because of the short time distance over which the study is conducted.

**Table 1:** Model ensemble for future projections. Lowest, median and highest models were selected by mean daytime WBGT across facilities, 2025–2040.

| Scenario | Rank | Model | Mean WBGT (°C) |
|---|---|---|---|
| SSP1-2.6 | Lowest | MPI-ESM1-2-HR | 24.25 |
|  | Median | MIROC6 | 24.82 |
|  | Highest | ACCESS-CM2 | 24.97 |
| SSP2-4.5 | Lowest | MPI-ESM1-2-HR | 24.31 |
|  | Median | ACCESS-CM2 | 24.88 |
|  | Highest | ACCESS-ESM1-5 | 24.99 |
| SSP5-8.5 | Lowest | MPI-ESM1-2-HR | 24.36 |
|  | Median | MIROC6 | 24.73 |
|  | Highest | ACCESS-CM2 | 25.01 |

We acknowledge, however, that there are fundamental differences between the ERA5-derived estimates of WBGT and those derived from NEX-GDDP-CMIP6. The former is reanalysis data, whilst the latter is a downscaled climate model output, bias-corrected against a different observational dataset. Additionally, deriving WBGT from daily rather than hourly inputs smooths out within-day extremes, so that the projected WBGT is cooler than it would be if hourly data were available. We did not recalculate the historical WBGT from daily ERA5 inputs to match, as this would have removed the extremes captured by the hourly data, and we did not bias-correct the projections, as the difference between the two datasets varied non-linearly across seasons and facilities. These differences meant that projected WBGT is cooler than the ERA5 data used to fit our models (by a mean of 1.3–1.9°C 2025–2040 versus 2016–2024). Our projections are therefore likely to underestimate the future impact of WBGT on service delivery.

### DHIS2 Data

As our focus was the change to health service utilisation and provision, rather than ill-health due to heat stress, in the first instance we focussed on appointment types that we posited would not be subject to need-driven change due to extreme WBGT (i.e. we considered to be “weather invariant”). For example, high WBGT is associated with cardiometabolic stress [40, 30], adverse birth outcomes [42], alongside general mortality. Consequently, after filtering based on data quality, we investigated the following: The total number of:

- cervical cancer screenings
- family planning appointments
- antenatal care (ANC) appointments
- postnatal care (PNC) appointments carried out within two weeks of birth
- follow-up family planning appointments (return after initial visit)

We note that two of these services - ANC and PNC - may be demand-driven, as pregnant women are vulnerable to high WBGT, and high temperatures are correlated with negative birth outcomes. In both these cases, it is ambiguous whether appointments recorded in DHIS2 are solely routine appointments, or whether emergency appointments that fall within the ante- or postnatal period would also be counted. Despite this, given the nature of the appointments, and that the majority will be routine, we include them in our study.

Then, as an additional metric of health service utilisation, we investigated inpatient admissions and outpatient attendance. Both of these general appointment types will include both voluntary and non-voluntary appointments. We removed data that were clear outliers (e.g. two orders of magnitude different from adjacent months), which we determine to be reporting errors.

We obtained these data from Malawi’s District Health Information Software (DHIS2; [24]) between January, 2011 and October, 2024. However, insufficient data before 2015 meant that only records for 2016-2024 were used. For inclusion, individual facilities had to have a minimum of 85% record completeness: on average, there were 379 facilities (310–447) facilities per indicator.

### Covariates

Alongside WBGT, we also included facility, calendar month, and zone-year fixed effects. These were chosen after a model selection procedure that dropped other factors that were collinear with facility (facility owner (Government, Christian Health Associations of Malawi (CHAM), Non-Governmental Organisation (NGO), or Private), whether it was urban or rural, altitude, district, and its Euclidean distance to the next closest facility).

The COVID-19 pandemic caused severe service disruption across Malawi [32]. We therefore included a dummy variable for the months April 2020 - December 2021 to control for these effects.

Previous research has found that monthly precipitation negatively impacts antenatal care service utilisation/provision in Malawi [29]. We therefore included total monthly precipitation (mm) for each clinic as a covariate.

### Relating DHIS2 data to WBGT

To estimate the impact of WBGT on health service delivery and utilisation, we fit two Quasi-Maximum Likelihood Estimation (QMLE) Poisson fixed-effects models for each service indicator. Both include facility, calendar-month and zone-by-year fixed effects.

The two models differ in their inclusion of WBGT covariates: model *M*_0_ predicts services without explicitly accounting for WBGT, whilst *M*_1_ includes *f* (WBGT*_it_*).

That is, *M*_0_ is given by:

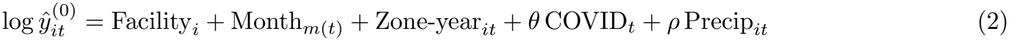

and *M*_1_ by:

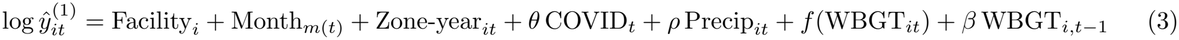

where the facility, calendar-month (*m*(*t*)) and zone-by-year terms are fixed effects, accounting respectively for differences between facilities, seasonal patterns, and changes in reporting and service delivery over time within each zone (Northern, Central, Southern). COVID*_t_* indicates the period in which the pandemic disrupted services, and Precip*_it_* is total monthly precipitation (mm). In *M*_1_, we modelled the effect of WBGT as a smooth curve, *f* (a B-spline with three degrees of freedom), where WBGT*_it_* is the highest 5-day running mean of daily-maximum WBGT (°C) in month *t* at facility *i*, and *β* captures the effect of the previous month’s value. We used a spline because both high and low temperatures have been associated with missed appointments [26, 12].

We fixed the degrees of freedom a priori rather than selecting per indicator, because information criteria are not well defined under Poisson QMLE and the pseudo-Akaike information criterion (AIC) was unreliable given the overdispersion; we explore the sensitivity to this choice in the Supplementary Information.

Adding WBGT improved model fit relative to otherwise identical models without WBGT for all service indicators, although the proportionate reduction in deviance was small (0.05–0.16% with three degrees of freedom).

We calculated the WBGT-associated disruption, as a percentage of expected services, as

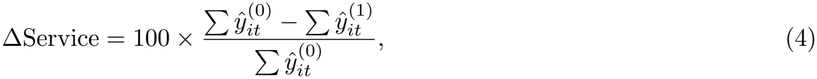

When ΔService *>* 0, there is a deficit of appointments when accounting for WBGT.

We obtained confidence intervals for ΔService using a leave-one-grid-cell-out jackknife: for each of the *G* grid cells, we recalculated Equation 4 excluding that grid cell, and estimated the standard error as 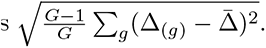. As WBGT is spatially correlated between neighbouring grid cells, we repeated the analysis clustering at the district level as a sensitivity analysis. Though this widened confidence intervals it did not change our results (SI Table 5).

### Estimating future impact appointments using the TLO model

We used the *Thanzi La Onse* (TLO; [15]) model to estimate the number of family planning (total), ANC, PNC, and cervical cancer screenings that would be expected to occur between 2025-2040. TLO is an individual-based model specifically calibrated to Malawi’s epidemiology, demography, and health system. Though it is implicitly calibrated to account for the impacts of weather, it does not explicitly account for the interactions of WBGT with these factors (i.e. there is no deliberate change in service volume with changes in WBGT). TLO has been adapted to consider precipitation-mediated interruptions to care [28], but as we consider precipitation as a covariate in this model, we do not allow for such disruptions to prevent over-inflation of the effect.

Due to uncertainty in how OPDs and IPDs are recorded in DHIS2, and consequently how that maps to appointment types in TLO, we omitted them from this portion of the analysis.

To generate our projections, we run the model under a “Status Quo” scenario, assuming continued trends of healthcare seeking behaviour, resource availability (including consumables, equipment, and bed-days), and that healthcare worker time is non-exhaustive and can accommodate all requested appointments.

### Outcomes

We report three outcomes of interest. The first is the projected disruptions to the healthcare service health-service volume associated with WBGT, defined as the difference between a weather-adjusted model (Model 1) and a no-weather counterfactual model (Model 0) fitted to the same data, per month and facility. We additionally summarise this difference restricted to hot facility-months, defined as those with WBGT above the national or district-level 95*^th^* percentile (approximately 32°C).

Then, using that established relationship, we project the future disruption due to WBGT from 2025 - 2040. We did this using the WBGT estimated from the NEX-GDDP-CMIP6 downscaled ensemble, across three SSPs: SSP1-2.6, SSP2-4.5 and SSP5-8.5.

We then use the projections from these scenarios in conjunction with projections from the *Thanzi La Onse* (TLO) model to estimate the number of appointments that will be affected between 2025-2040. TLO is a Malawi-specific, individual-based, multi-disease and healthcare system model [15]. For each district, year, and climate model, we calculated a district-level deficit (Equation 4) by pooling predictions across all facilities in that district included in the WBGT analysis, so that each facility’s contribution was weighted by its expected service volume (*ŷ_it_*^(0)^), and applied this pooled deficit to estimates of service volume generated by TLO.

We overlaid the 1940s WBGT on the same facility-months used in the fit (for family planning and cervical screening, whose data begin in 2019 and 2021, the corresponding years are 1944–1949 and 1946–1949), holding all other covariates at their observed values. We defined hot months under both scenarios by the 2016–2024 95^th^ percentile, and for each climate we calculated the difference between the WBGT-inclusive and no-WBGT models in those months. The share of hot-month losses associated with warming is one minus the ratio of services lost in 1940s hot months to services lost in 2016–2024 hot months.

## Results

Across the range of 5-day maximum WBGT (approximately 19.5–37.1 °C), there were non-monotonic relationships between appointments and WBGT. Figure 1 show “displacement curves”, plotting Δ*Service_i,t_* for specific values of WBGT. We see that most services follow a U-shaped trend, with both extreme WBGT values meaning a deficit in services predicted between the *M*_1_ and *M*_0_.

**Figure 1:**
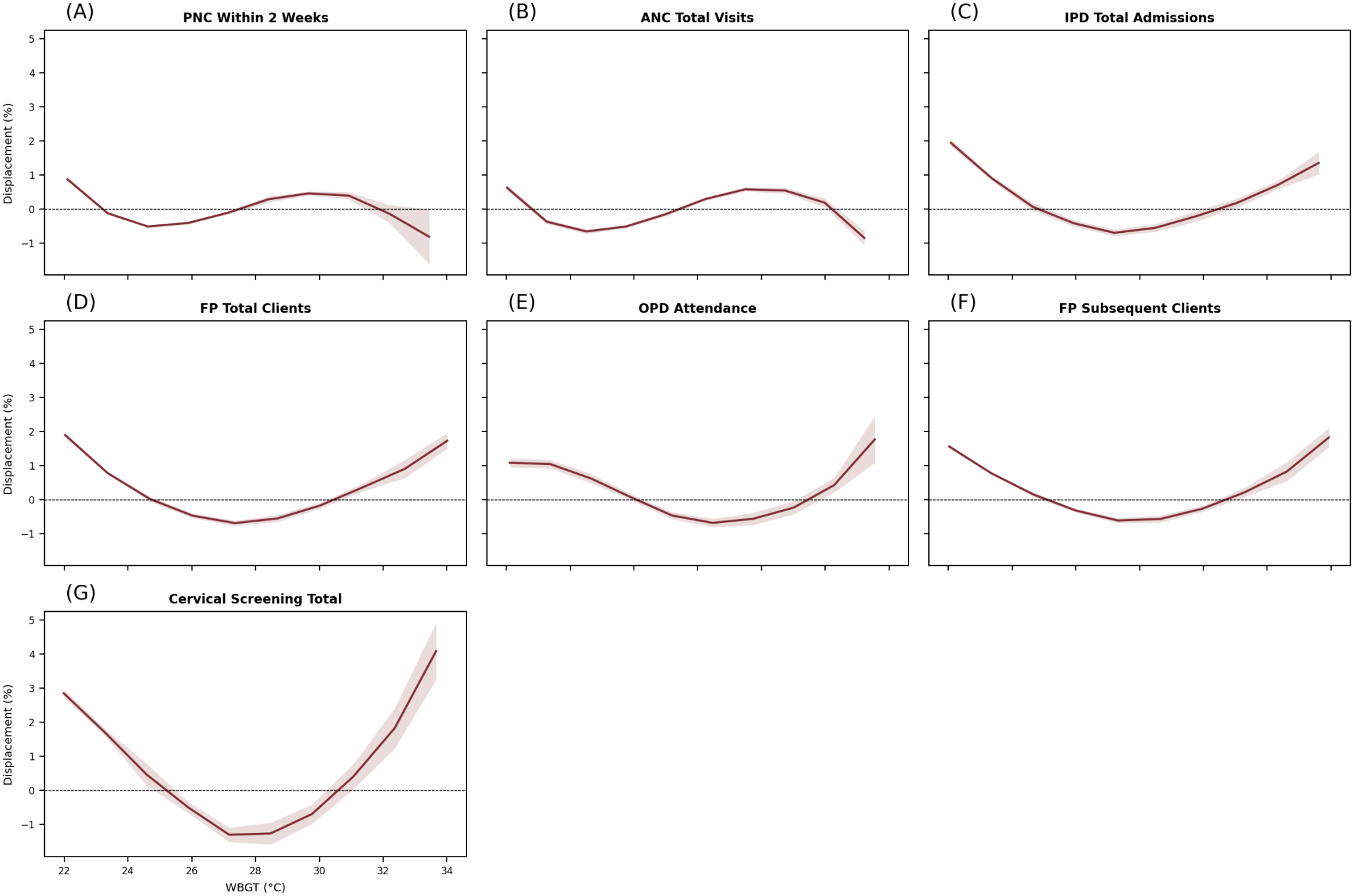
Displacement curves across all services. The shaded area denotes the 95% CI, as calculated using the jackknife CI. Where the line lies above the x-axis, it indicates that fewer services are predicted in the WBGT-inclusive model (i.e., there is a deficit in services).

**Figure 2:**
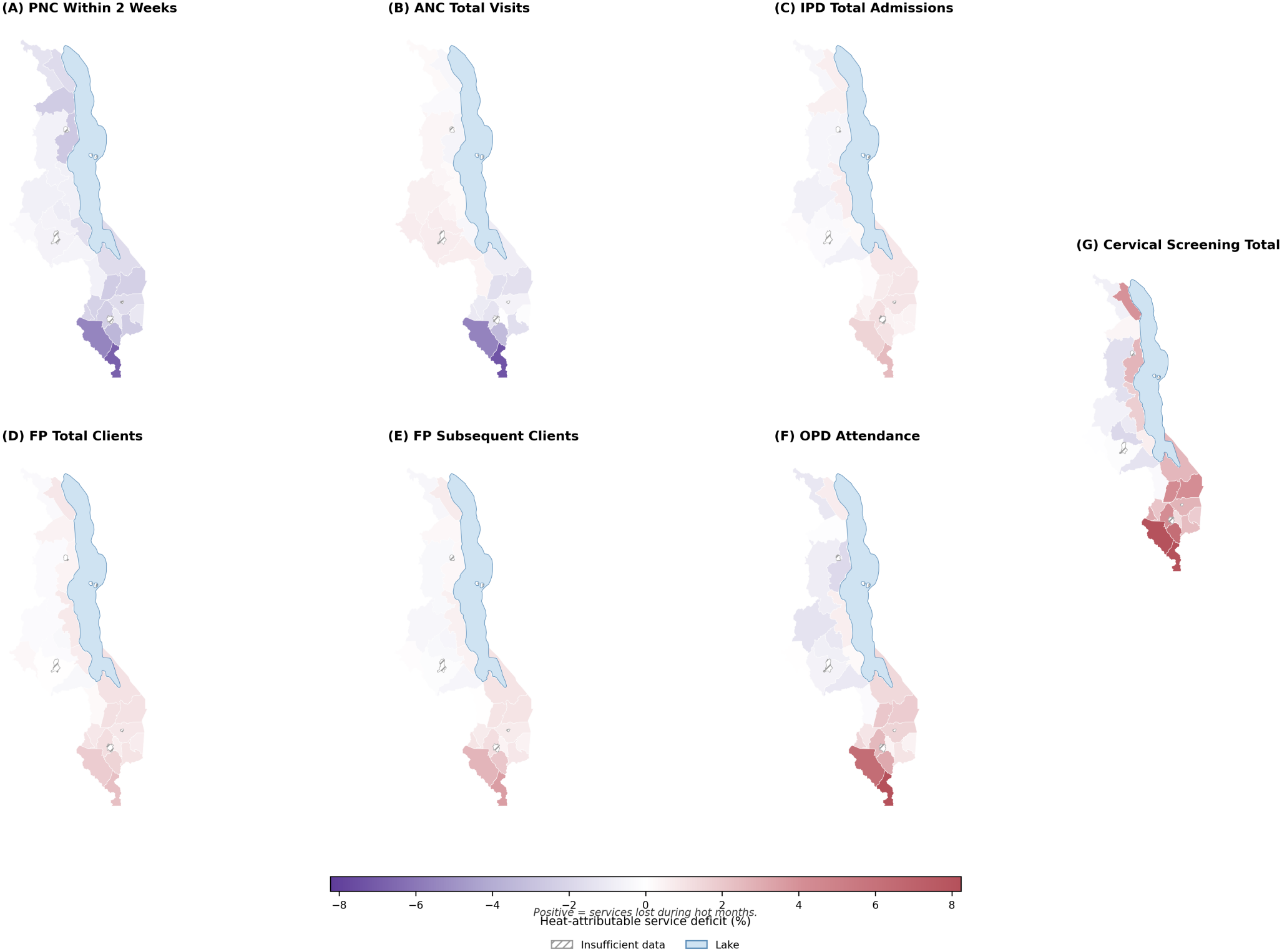
District-level differences in appointments by service for WBGT *≥* 95th percentile between 2016 - 2024.

Considering only hot months (i.e., those whose five-day maximum WBGT exceed the 95th percentile, nationally), high WBGT is associated with reduced uptake of elective/preventive services (FP, cervical screening), while ANC services increase. Our “baseline” services of OPD and IPD were also negatively affected (Table 2).

**Table 2:** Summary of health service utilisation during hot months (*≥* 95th percentile WBGT). Values are presented as estimated difference between the M1 and M0 models, where a positive sign indicates a deficit of services (95% confidence interval).

| **Indicator** | **Hot-Month Difference** | **Number of Hot-Month Observations** |
|---|---|---|
| Postnatal Care within 2 Weeks | −1.35(−1.54, −1.16) | 1687 |
| Total ANC Visits | −1.20(−1.41, −0.98) | 1573 |
| Inpatient Total Admissions | 1.26(1.12, 1.41) | 1834 |
| Family Planning Total Clients | 1.62(1.57, 1.67) | 1507 |
| OPD Attendance | 1.74(1.45, 2.04) | 2038 |
| Family Planning Subsequent Clients | 1.75(1.67, 1.83) | 1513 |
| Total Cervical Screening | 3.81(3.58, 4.04) | 705 |

These hot-month vulnerabilities were not evenly distributed across districts. Considering each district’s 95*^th^* percentile, we see that there were more severe deficits in appointments in the Southern Region. This is particularly true for cervical cancer screening and OPD attendance: in Nsanje, the worst-affected district, there was a deficit of 11.5% and 9.2% of these appointments, respectively. The Central Region was generally stable, with few projected differences between the models. However, it should be noted that creating regional estimates necessitated creating smaller samples, increasing uncertainty.

These historical trends are projected to continue. Under SSP2-4.5 (2025–2041), hot-month deficits were largest for cervical screening (3.0%; range across model tiers 2.2–3.3%) and OPD attendance (2.7%; 2.7–3.2%), with IPD admissions at 1.7% (1.6–1.8%) (Figure 3). PNC appointments, which historically increased during hot months, are projected to show a small increase under the median tier (-0.3%), although this was not consistent across tiers (-0.5 to 0.6%).

**Figure 3:**
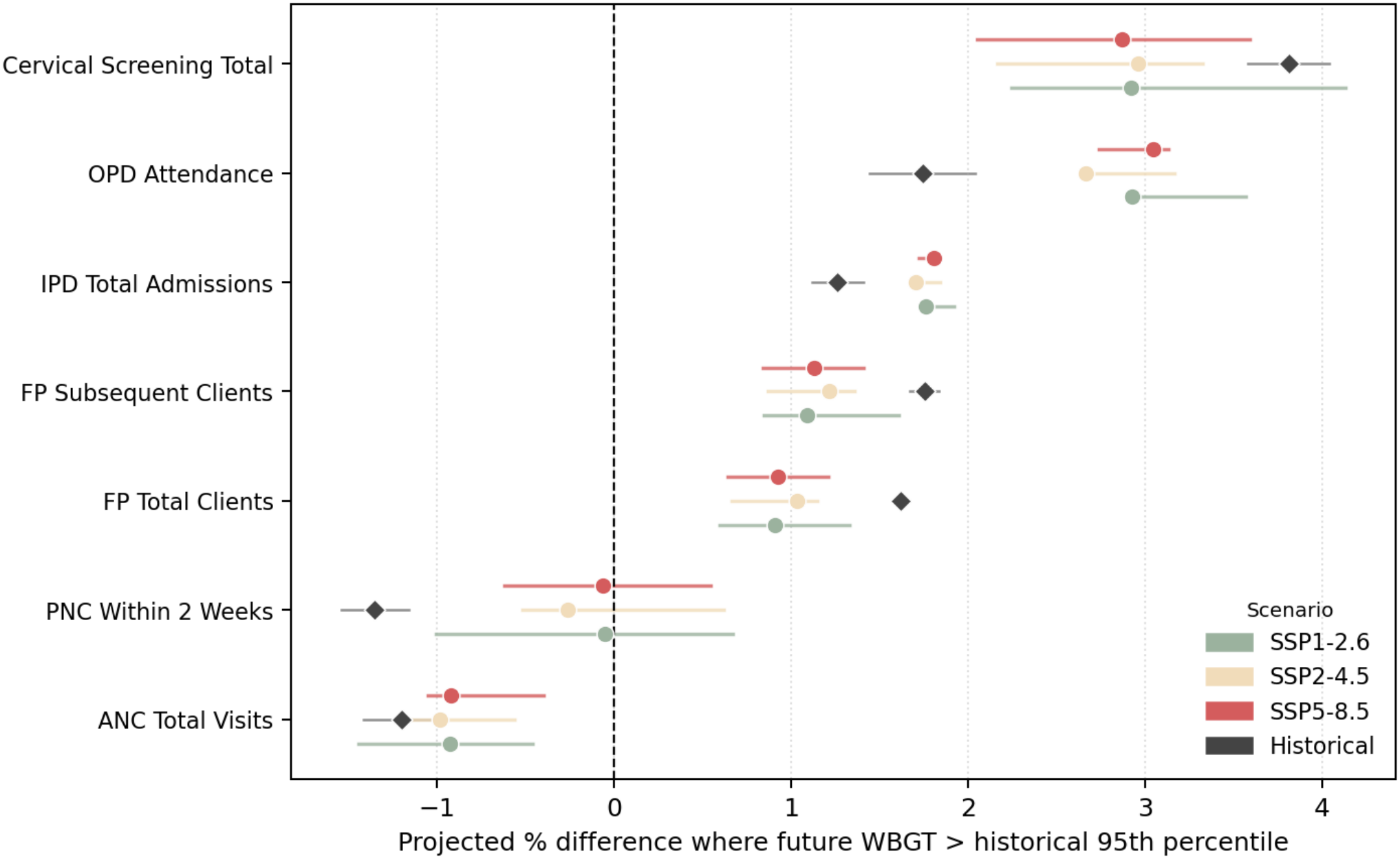
Hot-month difference in expected services under different climate scenarios. The error bars on those scenarios represent the climatic uncertainty under the lowest, median (dot) and highest-mean WBGT scenarios. The black dots indicate the “historical” estimates between 2016-2024.

Differences across SSPs remain modest at this near-term horizon (2025–2040), with the within-SSP climate models showing greater uncertainty.

Combining these exposure-response relationships with TLO-simulated appointment volumes, and using only facility-months exceeding the historical 95th percentile WBGT, we estimate that under SSP2-4.5 approximately 380,000 family planning services (140,000–480,000) and 4,000 cervical screenings (1,700–4,900) would be disrupted between 2025 and 2040 (Table 3). ANC is projected to increase relative to the WBGT-agnostic baseline (which also accounts for changes in fertility schedules and population growth), with around 6,900 additional appointments (1,800–11,000), while the change in PNC was close to zero (*−*620 to 500). Projected losses are concentrated in the Southern region, consistent with the historical estimates (2016–2024).

**Table 3:** Projected change in national service use in months exceeding the historical 95^th^ percentile WBGT threshold, applied to TLO-simulated service volumes, 2025–2040. Total change is the cumulative number of services over the period; % in hot months is the deficit within those months. Values are the median model tier, with the range across the three tiers in brackets. Positive values are services lost; negative values are heat-associated increases.

| Indicator |  | SSP1-2.6 | SSP2-4.5 | SSP5-8.5 |
|---|---|---|---|---|
| Cervical screening | Total change | 4,000 (1,400–7,100) | 4,000 (1,700–4,900) | 3,000 (1,900–5,200) |
|  | % in hot months | 2.9 (2.1–4.1) | 3.0 (2.2–3.4) | 2.7 (2.1–3.5) |
| Family planning (total) | Total change | 400,000 (110,000–580,000) | 380,000 (140,000–480,000) | 300,000 (150,000–460,000) |
|  | % in hot months | 0.9 (0.6–1.3) | 1.0 (0.7–1.2) | 0.9 (0.7–1.2) |
| PNC, mothers ≤2 weeks | Total change | −20 (−990 to 520) | −37 (−620 to 500) | 220 (−350 to 570) |
|  | % in hot months | −0.1 (−1.0 to 0.8) | −0.3 (−0.5 to 0.6) | 0.1 (−0.5 to 0.5) |
| ANC visits | Total change | −7,600 (−12,000 to −1,200) | −6,900 (−11,000 to −1,800) | −5,000 (−8,200 to −1,400) |
|  | % in hot months | −0.9 (−1.4 to −0.4) | −1.0 (−1.2 to −0.6) | −0.8 (−1.0 to −0.4) |

As a point of comparison, we used data from 1941-1949 to calculate WBGT, providing baseline values of WBGT before much of the 20th-century climate change. Though this still includes some amount of anthropogenic climate change, it offers a quasi-counterfactual that can be used as a comparator.

Under the 1941–1949 climate, months exceeding the 2016–2024 95^th^ percentile were less frequent (3.4–3.9% of facility-months, compared with 5%), and mean WBGT5x was 0.5–0.8°C lower (Figure 4). Within hot months, the deficit was larger under the 1940s climate for OPD attendance (2.1% vs 1.7%) and inpatient admissions (1.4% vs 1.3%), and smaller for family planning (total clients: 1.3% vs 1.6%). Taking both frequency and size into account, warming since the 1940s is associated with 14% of the services lost in hot months for OPD attendance, 16% for inpatient admissions and 30–31% for family planning. For cervical screening, whose comparison covers only 1946–1949, hot months were not less frequent under the earlier climate (5.4% vs 5.0%), and no share of its hot-month loss was associated with warming. The hot-month increases in ANC and PNC visits were smaller under the 1940s climate (ANC *−*0.9% vs *−*1.2%; PNC *−*0.8% vs *−*1.3%).

**Figure 4:**
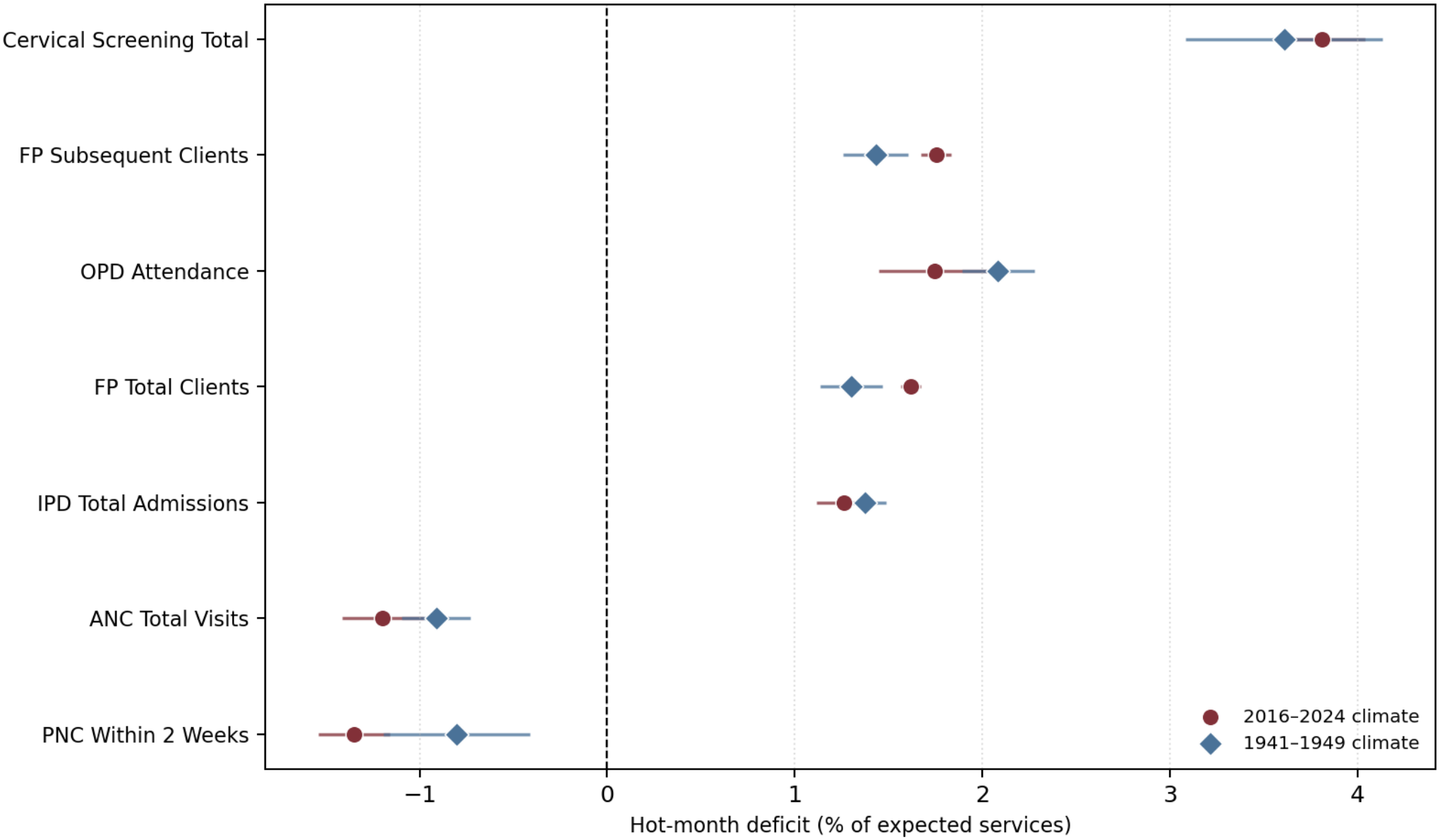
Hot-month difference in expected services under the 2016–2024 and 1941–1949 climates, with hot months defined by the 2016–2024 95^th^ percentile. Bars show 95% confidence intervals.

## Discussion

WBGT has been associated with negative impacts pertinent to health system resilience, namely morbidity and mortality, lower productivity, and in some instances, missed voluntary healthcare appointments. However, the evidence for the latter association is limited, especially in Sub-Saharan Africa.

Here, using routine data, we investigated the association between the five-day maximum WBGT and a range of healthcare appointments in Malawi. Generally, voluntary services (i.e. cervical cancer screening, family planning appointments), alongside the generic appointments of IPD and OPD, showed strong susceptibility to appointment deficits with high WBGT. This was compounded by regional vulnerabilities: in the Southern region, where up to 11.5% of appointments were affected in hot months. This coincides with those regions found to be at risk of high heat stress in Chisale *et al* [9]. Identifying the mechanism behind these responses is outside the scope of this study; however [9] notes that high temperatures threaten agricultural productivity. As most Malawians depend on agriculture [25], disruptions to their livelihood can reduce healthcare seeking behaviour, and may be related to the reduction in voluntary services.

Interestingly, we also observed a deficit in appointments at lower WBGT. As the metric is associated with heat stress, there is no value for which it is considered dangerously low, so this is not a physiological effect. Rather, these low WBGT are possibly coinciding with other weather conditions that are having an impact. For example, though precipitation in Malawi is positively associated with WBGT this is largely driven by seasonality, and for individual months, high precipitation is negatively correlated with WBGT (SI 7). We do adjust for mean monthly precipitation in the model, but this enters as a linear term and therefore does not account for interactions or any lagged effect. Additionally, it being at the monthly resolution, daily extremes are also unaccounted for; all of these could interact with WBGT and impact our findings.

ANC and PNC appointments stood out as either being WBGT-invariant or having an increased number of appointments recorded with high WBGT.There is little data on the impact of heat on healthcare service utilisation amongst pregnant and postpartum women, and what exists paints a complicated picture. As part of a focus group in Burkina Faso [19], healthcare workers reported that that women who must walk to clinics are less likely to do so in extreme heat, delaying appointments or eventually not turning up at all. Conversely, some in the study also reported that if heat adaptation infrastructure is in place (e.g. air conditioning), women are more likely to use the facility. However, this is relatively uncommon in Malawi.

Alternatively, our observed increase in ANC and PNC during hot months may be demand-driven. In the United States, extreme heat is associated with an increased number of emergency-related hospitalisations during pregnancy, which suggests an increase in ill health [17, 31]. Lacking a similar proxy of emergency service utilisation in Malawi (as DHIS2 does not distinguish from routine and emergency ANC or PNC appointments), it may be that we are observing unwell women attend ANC and PNC clinics in greater numbers.

In terms of projected impact, using the TLO model, we estimate that about 380,000 appointments could be disrupted due to high WBGT. Ambiguity in recording, and different definitions of appointments, precluded estimation of the future impact on IPD and OPD. However, this being facility-month aggregate data, we did not have individual-level data on the patients. Some socio-demographic groups are more at-risk from high WBGT than others [6]: having additional information on the nature of those who missed appointments would help to further examine these vulnerabilities and in the future target interventions. While we have estimated the disruption to a range of healthcare services, we are unable to link these with any health outcomes. In the absence of longitudinal studies or individual-level health data, this would require an individual-based simulation, such as found in [28].

In making our projections, we assume that the relationship between WBGT and appointment volume remains fixed over time. This is unlikely to be the case: healthcare seeking behaviour, outreach campaigns, the underlying demography and consequently demand, reporting quality - alongside actual adaptation efforts, such as adoption - will all vary between now and the end horizon of our projections.

Our comparison with WBGT from 1941-1949 suggests that warming since the mid-twentieth century has already changed service use during hot months. Importantly, this is not a formal attribution study, as the 1940s already includes some anthropogenic warming and we do not account for full climactic variability even in the absence of those changes.

There are some limitations associated with our WBGT, namely its dense data requirements and consequential reliance on approximations [18]. Even in the Liljegren method used here (considered to be a reliable physics-based approximation for empirical WBGT), data constraints can lead to biases in estimates. ERA5 reanalysis data were available at an hourly resolution, but the downscaled projection data only available at a daily. Consequently, we had to estimate the zenith angle to find the maximum daily WBGT.

We faced additional constraints with our DHIS2 data as it was only available at a monthly resolution. It is possible that there is a stronger association between contemporaneous WBGT and service disruptions, and including a monthly aggregate allows for catch-up appointments to occur, masking the true changes to healthcare utilisation that actually occurred. We are also unable to distinguish whether the deficits are due to patients missing appointments (demand-side disruptions) or because the healthcare providers were unable to meet demand due to reduced productivity, interrupted supply chains, *etc.* (supply-side disruption). Understanding the cause of disruptions is necessary for adequate adaptation and planning.

It is also possible that outreach campaigns drive service utilisation. Cervical cancer screenings, for example, can be the subject of outreach campaigns, and though it is offered as a routine service, it is also delivered via mobile units [**?**]. As a result, monthly screening volumes may reflect the timing of campaign, rather than responses to WBGT. We have tried to control for this via our fixed effects, which control for seasonal and annual patterns, they would not account for campaigns whose timing varies between facilities and years.

## Conclusion

Though there has been historically heterogenous evidence on the impact of extreme weather - in particular, high temperature and WBGT - on attendance of appointments, to date few have focussed on Sub-Saharan Africa. In this study, we find that there is generally a negative association between high WBGT and voluntary appointments, with up to an 11.5% decrease in the worst cases. In the future, cumulatively these results translate to a modelled estimate of around 380,000 appointments disrupted. These losses are concentrated in the hottest districts of the Southern region Chikwawa and Nsanje, potentially providing a guide to future adaptation efforts.

## Supplementary Methods

### Calculating meteorological variables

As shown in Equation 1, WBGT is a composite indicator that accounts for the natural wet bulb temperature (*T_nwb_*), the globe temperature (*T_g_*), and the ambient air temperature (*T_a_*). However, without direct measurement, these quantities must be approximated. We followed the Liljegren method [21], which involves iteratively solving *T_g_* and *T_nwb_*. The Liljegren method has been evaluated as the an accurate approximation of measured outdoor WBGT from widely-available climate inputs [20, 18].

We approximated the cosine of the solar zenith angle using latitude, longitude, and time of day following [18]. We estimated relative humidity using Buck formulation [7].

We also assume that the properties of the sensor (e.g. globe diameter, wick length), and land surface radiative properties are as described in [21].

As hourly data were not available for our future projections, we approximated maximum daily WBGT using daily maximum air temperature. We followed the same formula as above for calculating the cosine of the solar zenith angle, but used solar noon to estimate the afternoon peak.

Additionally, NEX-GDDP-CMIP6 does not estimate surface pressure or a direct/diffuse split of downwelling short-wave. In difference to the Liljegren method (which uses constant values of surface pressure at 1000 hPa and adopt a constant direct-beam fraction), we replaced both with an ERA5-derived estimates of per-cell long-term mean surface pressure and per-cell monthly-mean daytime direct-beam fraction.

### Sensitivity Analysis: Degrees of Freedom

We assessed our choice of spline complexity using temporal out-of-sample validation. For each indicator, we fitted *M*_1_ with B-splines of 3, 4, 6, 8, 12 and 20 degrees of freedom on data up to year *Y −* 1, and predicted held-out services in year *Y* , for *Y* = 2022, 2023, 2024. We assessed model performance was assessed using the mean held-out Poisson deviance.

Additional degrees of freedom did not improve predictive performance. Relative to 3 degrees of freedom, the mean held-out deviance (averaged across indicator–year comparisons) changed by +0.0004% (4 degrees of freedom), +0.00002% (6), +0.025% (8), +0.088% (12) and +0.116% (20). Performance in hot months deteriorated more with additional flexibility (up to +0.54% with 12 degrees of freedom), consistent with overfitting at the extremes of WBGT. We therefore selected three degrees of freedom as the most parsimonious specification for the primary analysis.

## Supplementary Results

### Sensitivity Analysis: Lagged WBGT

When considering delays in accessing care, it is important to consider the time scale over which these delays occur. It may be the case that missing an appointment in month *t* necessitates healthcare seeking in month *t + 1*. Many studies on WBGT include lags on the sub-monthly scale, though these studies use health as the outcome of interest (e.g. [22, 41]), which evolves over a different timescale to care seeking.

In our main text, we considered 1-month lags of WBGT. Here we investigate the sensitivity of the outcomes to removing those lags completely. Hot-month differences were similar to those from the model with one lag month (Table 4). Cervical screening had the largest deficit (3.41%; 95% CI 3.16 to 3.66, compared with 3.81% with the lag), followed by family planning (1.58–1.68%), OPD attendance (1.63%) and inpatient admissions (1.26%). ANC (*−*1.26%) and PNC (*−*1.21%) visits again increased during hot months. This suggests that, for some services, part of the heat-associated change in attendance is displaced to the following month rather than lost entirely.

**Table 4:** Summary of health service utilisation during hot months (*≥* 95th percentile WBGT) in models without lagged WBGT. Values are presented as estimated difference between the M1 and M0 models, where a positive sign indicates a deficit of services (95% confidence interval).

| **Indicator** | **Hot-Month Difference** | **Number of Hot-Month Observations** |
|---|---|---|
| Total ANC Visits | −1.26(−1.50, −1.02) | 1611 |
| Postnatal Care within 2 Weeks | −1.21(−1.38, −1.03) | 1731 |
| Inpatient Total Admissions | 1.26(1.13, 1.40) | 1897 |
| Family Planning Total Clients | 1.58(1.52, 1.64) | 1556 |
| OPD Attendance | 1.63(1.36, 1.90) | 2092 |
| Family Planning Subsequent Clients | 1.68(1.58, 1.78) | 1562 |
| Total Cervical Screening | 3.41(3.16, 3.66) | 724 |

**Table 5:** Hot-month difference in expected services (*≥* 95th percentile WBGT) with confidence intervals estimated by clustering at the grid-cell (main analysis) and district level. Values are presented as estimated difference (95% confidence interval). Positive values indicate fewer services during hot months.

| **Indicator** | **Grid cell** | **District** | **Hot-month observations** |
|---|---|---|---|
| Total Cervical Screening | 3.81 (3.58, 4.04) | 3.81 (3.43, 4.20) | 705 |
| Family Planning Subsequent Clients | 1.75 (1.67, 1.83) | 1.75 (1.65, 1.86) | 1513 |
| OPD Attendance | 1.74 (1.45, 2.04) | 1.74 (1.22, 2.26) | 2038 |
| Family Planning Total Clients | 1.62 (1.57, 1.67) | 1.62 (1.57, 1.67) | 1507 |
| Inpatient Total Admissions | 1.26 (1.12, 1.41) | 1.26 (0.97, 1.55) | 1834 |
| Total ANC Visits | −1.20 (−1.41, −0.98) | −1.20 (−1.59, −0.80) | 1573 |
| Postnatal Care within 2 Weeks | −1.35 (−1.54, −1.16) | −1.35 (−1.62, −1.08) | 1687 |

### Sensitivity Analysis: Monthly mean WBGT

The monthly mean WBGT and the 5-day monthly maximum WBGT were highly collinear, and therefore were not included together as predictors in the same model. The 5-day monthly maximum WBGT was featured in our main text; here we include models which only have monthly mean WBGT.

Using monthly mean WBGT, hot-month deficits were smaller than with the 5-day maximum for OPD attendance (0.85%; 95% CI 0.16 to 1.54) and family planning (1.13–1.24%), and similar for inpatient admissions (1.25%) and cervical screening (3.54%) (Figure 5). The hot-month increase in PNC visits was smaller (*−*0.37%), while the increase in ANC visits was larger (*−*1.47%). The attenuation for OPD, family planning and PNC is likely because monthly mean WBGT obscures periods of extreme heat, resulting in a less acute measure of heat exposure.

**Figure 5:**
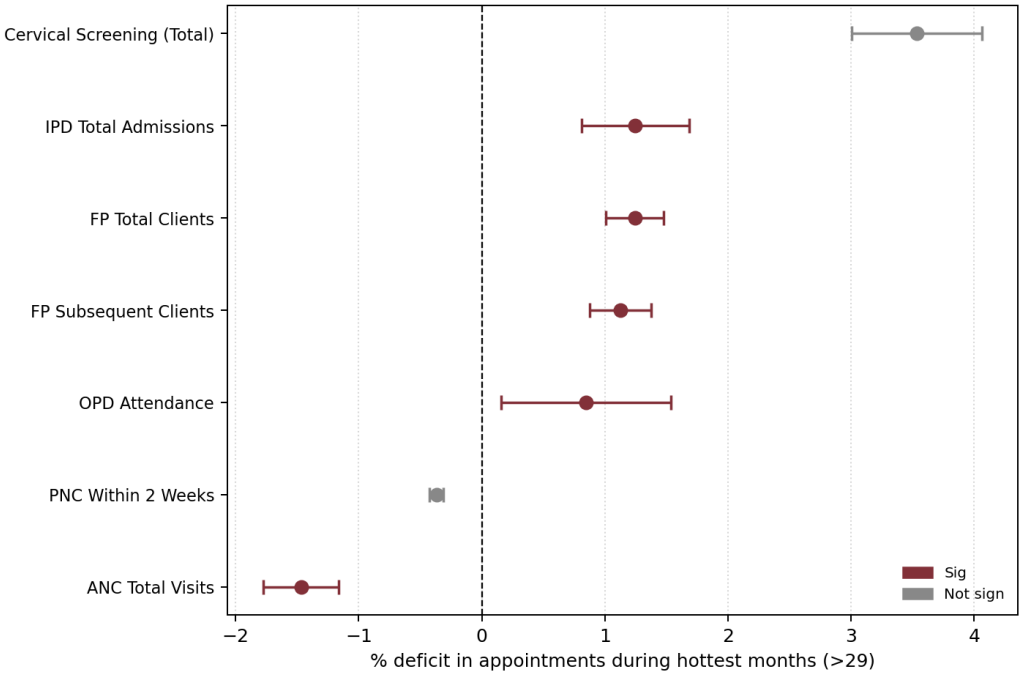
Hot-month (*>* 95^th^ percentile WBGT) deficits for the monthly mean WBGT between 2016–2024. Bars show the 95% confidence interval.

Considering the future climate, we used the same model ensemble to project the impact of WBGT (Table 1). As with the results in the main text, we did not see large changes in projected disruptions between SSP scenarios (Figure 6). The relatively short time horizon (15 years) likely contributed to this, as did the monthly resolution of the data, which could average out extremes.

**Figure 6:**
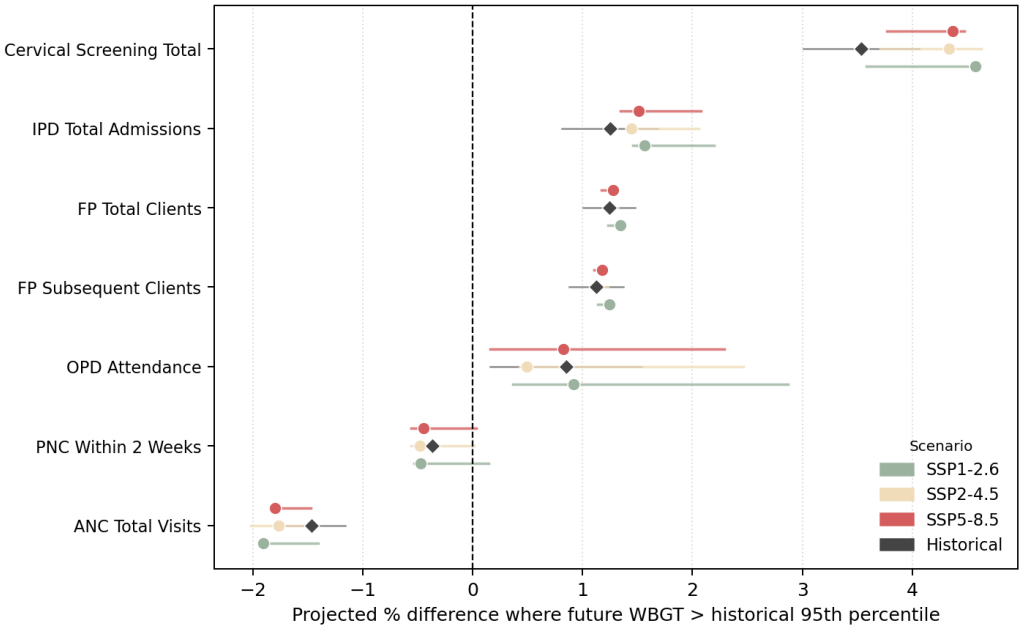
Hot-month (*>* 95^th^ percentile WBGT) deficits for the monthly mean WBGT across future climate scenarios. Bars show the uncertainty across within-SSP model scenarios.

**Figure 7:**
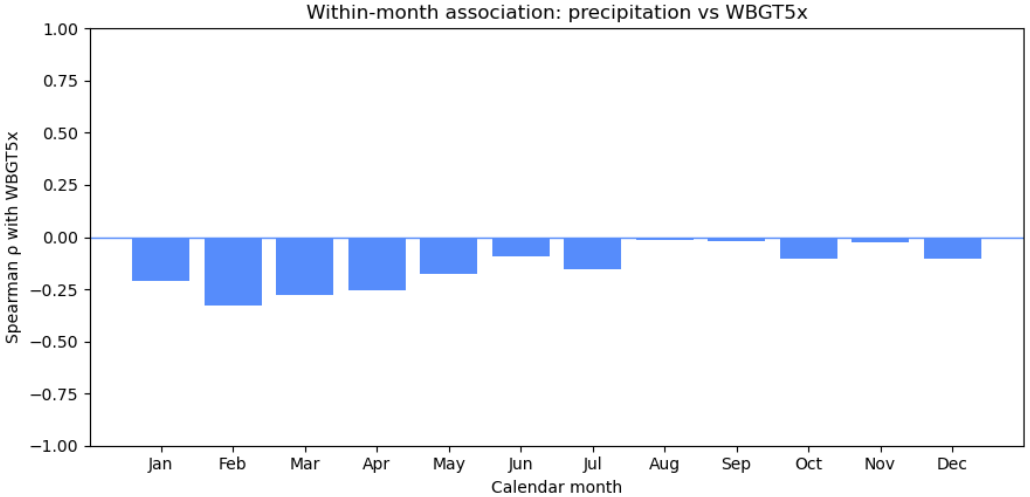
Correlation between total monthly precipitation (mm) and the five-day maximum WBGT between 2015-2024 in Malawi.

### Correlation between WBGT and variables

WBGT is a composite measure, and highly seasonal in Malawi. However, it also coincides with other weather events, which may drive some of the trends we observe.

Precipitation is known to negatively impact healthcare service provision and utilisation ([29]). Using the Spearman rank correlations, we found that across all months, there was a positive correlation between precipitation and the five-day maximum WBGT (*ρ* = 0.55). However, looking at specific months, there was a negative correlation: higher precipitation coincided with lower WBGT (-0.329 to -0.016; peak negative correlation in February). This correlation may help to explain why lower WBGT are associated with fewer appointments in our study.

### Sensitivity Analysis: Spatial Clustering

In the main analysis, we clustered standard errors and estimated confidence intervals at the grid-cell level, as this is the level at which WBGT is assigned. However, WBGT is spatially correlated, so neighbouring grid cells are unlikely to be independent, which may lead to confidence intervals that are too narrow. To assess this, we repeated the analysis clustering at the district level (28 districts) rather than the grid-cell level (118–140 grid cells, depending on the indicator), so that neighbouring grid cells within the same district are grouped together. We applied the same leave-one-cluster-out jackknife, omitting one district at a time.

Our analysis showed that confidence intervals did widen for most indicators, but at no point widened enough to include zero. Our broader conclusions, therefore, are not sensitive to the grid-cell vs district clustering choice.

## Data Availability

The code used for this study is publicly available at https://github.com/UCL/TLOmodel a final version will be made available after the review process. The climate data is freely available from ECMWF and NASA the appointments data is held by the Malawi Ministry of Health.

